# Gut microbiota composition and social-emotional and behavioural symptoms across childhood: The FinnBrain Birth Cohort Study

**DOI:** 10.64898/2026.11.30.26369059

**Authors:** Jenni Korteniemi, Laura Perasto, Thomaz F.S. Bastiaanssen, Minna Lukkarinen, Hasse Karlsson, Nitin Bayal, Santosh Lamichhane, Heidi Isokääntä, Eveliina Munukka, Abhijit Paul, Alex M Dickens, Akie Yada, Elisabeth Nordenswan, Fiia Takio, Riikka Korja, Leo Lahti, Linnea Karlsson, Anna-Katariina Aatsinki

## Abstract

Evidence suggest that gut microbiota is associated with mental health disorders via the gut-brain axis. Research in children remains scarce and has mostly focused on autism spectrum disorders and is often limited to single-timepoint microbiota measurements. This study examined the cross-sectional, longitudinal and prospective associations between gut microbiota composition and social-emotional and behavioural symptoms in children aged 2-9 years. Participants (n=886) were recruited from the FinnBrain Birth Cohort study. Faecal samples collected at 2.5, 6, and 14 months, and 2.5 and 5 years, were analysed using deep, short-read metagenomic sequencing. Symptoms were assessed with Brief Infant-Toddler Social and Emotional Assessment (BITSEA) at 2 years and Strengths and Difficulties Questionnaire (SDQ) at 4, 5 and 9 years. Latent profile analysis identified symptom profiles and microbiota diversity trajectories across childhood, while mixed-effects models and the Bayesian DiPPER method examined longitudinal species-symptom associations. Sex-specific associations were investigated using moderation and stratified analyses. Latent profile analysis identified distinct profiles of social-emotional and behavioural symptoms. Modest associations were found between the gut microbiota and child symptoms. Increased *Clostridium* and *Veillonella* species, among others, were found in children exhibiting increasing autism spectrum disorder -related symptoms across childhood. Multiple species, including increased Bacteroides species and decreased Firmicutes species, were found in children with higher conduct problems at 5 years of age. In addition, various species were associated with internalizing symptoms profile exclusively in boys. Future research utilizing functional data to discover the metabolic capacity of the gut microbiota is needed to further investigate the underlying mechanisms.

## Introduction

Mental health disorders are the leading cause for disability in children and adolescents globally^1^. It is shown that various early life exposures, such as malnutrition, parental mental health disorders, and other adversities are important risk factors for developing a mental disorder later in life^2,3^ and disorders with early onset in childhood are likely to continue in adolescence and adulthood^4^. The early recognition of potential risk factors potentially promotes prevention^5^.

Early life years are recognized as a critical sensitivity period for both gut-brain-axis and immunity development with potential influence on long-term health^6–10^. In addition, there is increasing evidence that gut microbiota composition (GMC) is associated with various mental health disorders via gut-brain*-*axis in animal models and in adults^11,12^. The gut-brain-axis is a bidirectional pathway connecting the gut microbiota and the brain, that works via vagus nerve, hypothalamus-pituitary-axis, immune system, enteroendocrine system, neurotransmitters, tryptophan metabolism, and microbiota-derived metabolites, such as short-chain fatty acids (SCFAs)^11,13–17^. Among infants and toddlers, associations between GMC, temperament^18,19^ and altered behaviour^20–22^ have been observed. In older children, GMC is reportedly altered in autism spectrum disorders (ASD)^23,24^ and attention-deficit and hyperactivity disorder (ADHD)^25,26^. There are far less studies about GMC and internalizing and externalizing symptoms^27^, although there seems to be evidence that the GMC is associated with depression and anxiety symptoms as well^28^. As different mental health disorders differ significantly in their pathophysiology (i.e. genetic factors have a greater influence on the development of ASD, whereas stress and environmental factors contribute more to internalizing and externalizing symptoms^29,30^), it is important to study the associations between the GMC and a broader spectrum of clinical and subclinical manifestations.

Most studies in children have used cross-sectional setting^31–34^, only few studies with multiple timepoints of both faecal sample collection and child symptom assessment^35,36^. Furthermore, even when a longitudinal study design has been employed, GMC is rarely assessed at multiple time points. Therefore, it is unknown whether gut microbiota development and social-emotional and behavioural development are jointly associated over time, or whether early gut microbiota alterations predict social-emotional and behavioural symptoms later in childhood. A longitudinal approach can reveal potential temporal associations between GMC and children’s social-emotional and behavioural symptoms, facilitating early risk identification and potential therapeutic innovations in mental health.

The aim of this study was to investigate the associations between child GMC from 2.5 months to 5 years of age and later social–emotional and behavioural symptoms assessed between 2 and 9 years of age in a cohort sample. To address this within a longitudinal framework, we constructed developmental trajectories of gut microbiota alpha diversity and identified profiles of social–emotional symptom patterns across childhood. We also studied the association between gut microbiota development from 2.5 months to 5 years and cross-sectional social–emotional symptoms at 5- and 9-year timepoints. Sex differences in these associations were explored. We examined internalizing symptoms, externalizing symptoms, and ASD-related symptoms separately, as we hypothesized that the associations between gut microbiota characteristics and various symptom domains differ due to the considerable heterogeneity in pathophysiology and clinical presentation such as comorbidity of somatic symptoms^37–39^. Since males appear to be particularly susceptible to early life microbiome changes^40,41^, we hypothesized potential associations to be more pronounced in boys.

## Methods

### Study population and participants

Study participants were from the Finnbrain Birth Cohort Study^42^. Children were born between 2012 and 2015. Families were recruited during pregnancy at the first ultrasound visit at 12 gestational weeks in South-Western Finland and Åland Islands (mothers n=3808). Parents sufficiently fluent in either Finnish or Swedish and with normal first ultrasound result were included in the study. In this study population, we included children whose parents had collected a faecal sample and whose mothers had returned at least one questionnaire regarding child’s social-emotional development (Figure 1). Information on mode of delivery and child birthweight was received from hospital registers. Information on mother’s and child’s health was received from questionnaire data collected at study visits at 14, 24 and 34 gestational weeks and at 3, 6 and 12 months and at 2, 5 and 9 years postpartum. Child sex was defined as biological sex assigned at birth.

**Figure 1:**
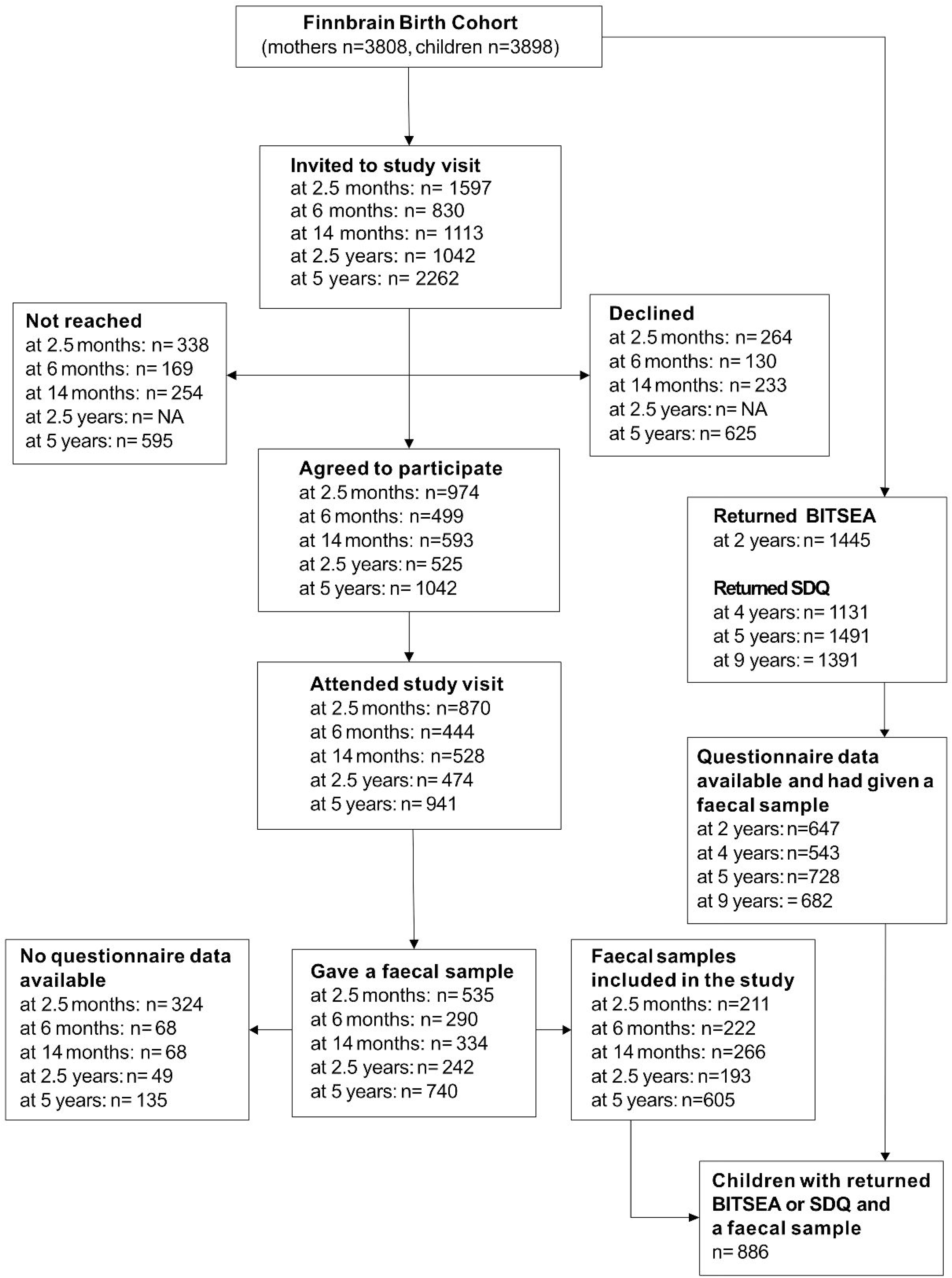
Flow chart on study population selection. NA = not available.

### Faecal samples and gut microbiota analysis

Faecal samples were collected at 2.5, 6, 14 and 30 months and 5 years by parents at home and brought to the laboratory within 24 hours. Samples that were frozen within 48 hours after defecation were sequenced. Parents were given written and oral instructions for the sample collection. The samples were collected in plastic tubes, and parents were instructed to store the sample in a refrigerator. The samples were processed in the Medical Microbiology laboratory of the Research Center for Infections and Immunity, University of Turku. The sample collection time was reported. More detailed information on the faecal sample collection can be found in the studies by Aatsinki et al.^43,44^. Sample volume for DNA extraction was 100 mg. The DNA was extracted using a semi-automatic instrument Genoxtract with DNA stool kit (HAIN life science, Germany). DNA concentrations were measured with Qubit fluorometer using Qubit dsDNA High Sensitivity Assay kit (Thermo Fisher Scientific, USA). Prior the extraction, the samples were homogenized with glass beads and lysis buffer at 1000 rpm/3 min. The supernatant (800 μL) of homogenate was then transferred to clean tubes and the extraction proceeded according to the manufacturer’s protocol. The libraries were prepared with Illumina standard protocols with 5 PCR cycles with input DNA volume 212 ng on average. The libraries underwent short-read metagenomic sequencing with Illumina NovaSeq 6000 in the Finnish Functional Genomics Centre, Bioscience Turku, Finland. Each of the sequencing runs included a positive (mock community) and negative controls. The samples were randomized to the library preparation batches.

### Metagenomic sequence data preprocessing

Metagenomic sequencing data were processed using reproducible workflows. Samples from the 2.5-month time point were processed using the nf-core/taxprofiler pipeline (v1.2.3), whereas samples from the 6-, 14-, and 30-month and 5-year time points were processed using a Snakemake (v7.17.1) workflow. Initial quality control of raw sequencing reads was performed using FastQC (v0.12.1), with summary reports aggregated using MultiQC (v1.27) for the 2.5-month samples and MultiQC (v1.19) for the later time points. Host-derived sequences were removed by aligning reads against the human reference genome (T2T-CHM13, version CHM13v2.0) using Bowtie2 (v2.5.2 for the 2.5-month samples and v2.5.3 for the later time points), and unmapped reads were retained for downstream microbial analyses. Taxonomic profiling was performed using MetaPhlAn (v4.1.1) with the mpa_vJun23_CHOCOPhlAnSGB_202403 marker gene database, enabling species-level characterization of microbial communities.

Data preprocessing was executed on the CSC – IT Center for Science Puhti supercomputing environment. Workflow execution and job scheduling were managed through the Slurm workload manager.

### Child symptoms assessment

Child social-emotional and behavioural symptoms were assessed using questionnaires filled in by mothers and returned at 2, 4, 5 and 9 years of age. At 2 years, child symptoms were assessed using Brief Infant-Toddler Social and Emotional Assessment (BITSEA)^45^. The questionnaire includes factors measuring internalizing and externalizing problems, dysregulation, autism spectrum disorder, and rear clinically relevant red flag items. In this study, we utilized the total problem score, internalizing and externalizing symptoms subscales and autism spectrum disorder subscale. Cronbach’s α values ranged from 0.56 to 0.68 (Supplementary Table S1).

At child age of 4, 5 and 9 years, child symptoms were assessed using the Strengths and Difficulties Questionnaire (SDQ)^46^. It consists of 25 items divided in five scales: Emotional symptoms, Conduct problems, Hyperactivity-inattention problems, Peer relationship problems, and Prosocial behaviour. In this study, Emotional symptoms, Conduct problems, Hyperactivity-inattention problems and Peer relationship problems in addition to total problems score were used in the analyses. Cronbach’s α values ranged from 0.51 to 0.86 (Supplementary Table S1). Cronbach’s α values of BITSEA and SDQ show low to adequate internal consistency, which is in line with previous studies in the general population^47–49^.

### Analytical approach

Child social-emotional and behavioural outcomes were examined using two approaches. (1) First, cross-sectional continuous problem scores at ages 5 and 9 years were analysed separately. These are referred to as *problems* in the Results and Discussion. (2) Second, four latent profile analyses were constructed using repeated assessments across childhood: total social-emotional symptoms (BITSEA and SDQ total problem scores), internalizing symptoms (BITSEA internalizing and SDQ emotional problems scores), externalizing symptoms (BITSEA externalizing and SDQ hyperactivity and conduct problems scores), ASD-related symptoms (BITSEA autism spectrum disorder and SDQ peer relationship problems scores). Profiles are referred to as *symptoms* in the Results and Discussion.

### Confounders

Confounding variables were chosen *a priori* based on previous literature^21,31,50^.Models were adjusted for child age at faecal sample collection, biological sex, maternal education (up to 12 years/12–15 years/over 15 years), and maternal depressive and anxiety symptoms. Maternal symptoms were assessed using the Edinburgh Postnatal Depression Scale Edinburgh Postnatal Depression Scale (EPDS)^51^, and anxiety symptoms using the anxiety subscale of the Symptom Checklist-90 (SCL-90)^52^, based on questionnaire data collected at 3 and 6 months and 1, 2, and 5 years. Measurements were scaled and averaged together to obtain a continuous score.

Breastfeeding status (any/none), was omitted because only ∼2% of children were never breastfed. Sensitivity analyses excluded children who had received antibiotics within six months before sampling. Parental reports of antibiotics use were available for 2 children at 2.5 months, 5 at 6 months, 22 at 14 months, 25 at 30 months, and 92 at 5 years. Models were additionally adjusted for sequencing depth. Results were similar and are presented in the Supplementary file.

### Statistical analyses

Microbiome analyses were performed in RStudio (4.5.1)^53^ using the libraries mia (version 1.16.1)^54^, lcmm (version 2.2.1)^55^, and ggplot2 (version 4.0.0)^56^. Latent profile analyses for child’s symptoms were performed in Mplus (Version 9)^57^. Microbiome data was examined at the species level with filtering thresholds of 10% prevalence and 1% detection. Abundances were transformed using the robust centred log-ratio (rCLR) which accommodates zeros without pseudocounts^58^. P-values were corrected using the FDR procedure separately for each social-emotional outcome.

### Latent profiles for social-emotional symptoms

Separate latent profile analyses (LPA) were formed for total social-emotional, internalizing, externalizing, and ASD-related symptoms across childhood. For each domain, models with 1-6 profiles were estimated using scaled continuous symptom scores. Six variance–covariance structures were examined (Supplementary Table S2).

Models were estimated using maximum likelihood with robust standard errors. Missing data were handled using full information maximum likelihood. The optimal number of profiles was determined based on Akaike Information Criterion, Bayesian Information Criterion, Lo–Mendell–Rubin likelihood ratio test, entropy, average posterior classification probabilities, profile prevalence, and clinical relevance.

### Alpha diversity

Observed richness and Shannon diversity were analysed both as continuous outcomes (model M1) and as longitudinal trajectories (M2). The following linear mixed effects models were formed to examine the associations between alpha diversity and child’s symptoms:

M1: alpha diversity∼intercept+symptoms+age+confounders+(1|ID),

where each continuous alpha-diversity index and symptom variable was examined individually. Age was modelled using piece-wise linear function with breakpoints at 6, 14 and 30 months. Models included a child-specific random intercept and were adjusted for the cofounders described above. Symptom-by-sex interactions were added to assess sex moderation.

Longitudinal trajectories were identified separately for each alpha diversity index using latent class mixed-effects models (hlme function, lcmm package; ^55^). The following formula was used:

M2: alpha diversity∼intercept+age+age^2^+(1+age|ID),

where alpha diversity was modelled as a function of centered child age using linear and quadratic age terms to allow for a curved developmental trajectory. A child-specific random intercept and random slope for age were included.

Models with 1-6 trajectories were fitted. Age effects were profile-specific and random-effect variances were allowed to vary between trajectories (nwg = TRUE). To reduce the influence of local maxima in the likelihood optimisation, models were estimated using grid search (200 random initialisation, maximum of 20). Number of latent trajectories was determined based on BIC, AIC, entropy, prevalence, and interpretability.

Associations between trajectory groups and symptoms were tested using Kruskal-Wallis or Chi-squared test, as appropriate. These analyses were unadjusted because of the unequal trajectory group sizes (largest n = 848, smallest n = 37), and were conducted in the whole study population and stratified by sex.

### Beta diversity

Associations between microbial community composition and child symptoms were examined individually using distance-based redundancy analysis (dbRDA, addRDA function, mia package) based on Euclidean distance of rCLR-transformed abundances (robust Aitchison distance). PERMANOVA (999 permutations) was performed using marginal test (by=margin), with symptoms as the variable of interest while adjusting for sampling timepoint. Homogeneity of multivariate dispersions was assessed to evaluate potential differences in dispersion. To assess moderation effect by sex, symptom-by-sex interactions were added. Models were adjusted for confounders described above, with child age included as a categorical variable.

### Differential abundance and prevalence analyses

Differential abundance analyses (DAA) were conducted for each species using linear mixed effects models:

M3: rCLR abundance∼intercept+symptoms+age+confounders+(1|ID),

where symptoms, age, and confounders were used as described above. Symptom-by-sex interactions were added to assess sex moderation.

Differential Prevalence Analysis (DPA) was performed using the Bayesian method DiPPER^59^. Four chains and 1000 Markov chain Monte Carlo iterations per chain were used.

## Results

### Study population characteristics

Study population included 886 children, of which 401 (45%) were girls and 485 (55%) were boys. BITSEA questionnaire was returned at the child mean age of 2.05 years, while SDQ questionnaires were returned at the child mean age of 4.06, 5.19 and 9.24 years. Faecal samples were returned at the child mean age of 2.2 months, 6.3 months, 14.3 months, 2.5 years, and 5.6 years. Among the participants included in the study population, 517 (58%) had given one faecal sample, 200 (23%) two samples, and 169 (19%) three or more samples. (Table 1)

**Table 1.** Characteristics of the study population.

|  | **Boys** | **Girls** | **Overall** |
|  | (N=485) | (N=401) | (N=886) |
|---|---|---|---|
| **Maternal information** |  |  |  |
| Age; mean (SD) | 31.28 (4.14) | 30.95 (4.43) | 31.13 (4.28) |
| Education; n (%) |  |  |  |
| up to 12 years | 106 (22.2) | 86 (21.7) | 192 (22.0) |
| 12-15 years | 139 (29.1) | 123 (31.0) | 262 (30.0) |
| over 15 years | 232 (48.6) | 188 (47.4) | 420 (48.1) |
| Missing | 8 (1.6) | 4 (1.0) | 12 (1.4) |
| Smoking during pregnancy; n (%) | 45 (9.3) | 37 (9.2) | 82 (9.3) |
| Primiparity; n (%) | 254 (52.4) | 210 (52.4) | 464 (52.4) |
| Depressive symptoms*; mean (SD) | 4.87 (3.63) | 4.59 (3.24) | 4.74 (3.46) |
| Anxiety symptoms**; mean (SD) | 3.48 (3.83) | 3.25 (3.35) | 3.37 (3.62) |
| Missing | 0 (0) | 1 (0.2) | 1 (0.1) |
| **Childs’ information** |  |  |  |
| Gestational age (GA); mean (SD) | 39.66 (1.84) | 39.89 (1.48) | 39.76 (1.69) |
| Birthweight |  |  |  |
| Small for GA; n (%) | 11 (2.3) | 6 (1.5) | 17 (1.9) |
| Appropriate for GA; n (%) | 459 (95.4) | 371 (94.4) | 830 (95.0) |
| Large for GA; n (%) | 11 (2.3) | 16 (4.1) | 27 (3.1) |
| Missing | 4 (0.8) | 8 (2.0) | 12 (1.4) |
| Delivery mode; n (%) |  |  |  |
| Vaginal | 394 (81.7) | 318 (80.1) | 712 (80.4) |
| Caesarian Section | 88 (18.3) | 79 (19.9) | 167 (18.8) |
| Missing | 3 (0.6) | 4 (1.0) | 7 (0.8) |
| Breastfeeding |  |  |  |
| Fully breastfed over 4 months | 299 (65.9) | 266 (71.9) | 565 (68.6) |
| Fully breastfed 1 to 4 months | 90 (19.8) | 78 (21.1) | 168 (20.4) |
| Partial | 55 (12.1) | 21 (5.7) | 76 (9.2) |
| None | 10 (2.2) | 5 (1.4) | 15 (1.8) |
| Missing | 31 (6.4) | 31 (7.7) | 62 (7.0) |
| **Faecal sample sizes; n** |  |  |  |
| 2.5 months | 123 | 88 | 211 |
| 6 months | 119 | 103 | 222 |
| 14 months | 141 | 125 | 266 |
| 2.5 years | 112 | 81 | 193 |
| 5 years | 339 | 266 | 605 |
| **Social-emotional symptoms assessment sample sizes; n** |  |  |  |
| 2 years | 356 | 291 | 647 |
| 4 years | 308 | 235 | 543 |
| 5 years | 395 | 333 | 728 |
| 9 years | 361 | 321 | 682 |
| **Diagnoses by 9 years of age** |  |  |  |
| F84.0 Childhood autism | NA*** | NA | 6 |
| F32-33 Depressive episode or disorder | NA | NA | 9 |
| F40 Anxiety disorders | NA | NA | 10 |
| F84.9 Pervasive developmental disorder, unspecified | NA | NA | 8 |
| F90.0 Disturbance of activity and attention | 70 | 29 | 99 |
| F90.9 Hyperkinetic disorder, unspecified | 18 | 8 | 26 |
| F93.89 Other or unspecified childhood emotional disorders | 22 | 14 | 36 |

Note: \*The average depressive symptoms score was calculated based on Edinburgh Postnatal Depression Scale (EPDS) from seven timepoints; 3 months, 6 months, 1, 2, 4, 5 and 9 years of child’s age. \*\* The average general anxiety symptoms score was calculated based on Symptom Check-List-90 (SCL-90, anxiety subscale) from six timepoints; 3 months, 6 months, 2, 4, 5 and 9 years of child’s age. \*\*\* NA = not available. Due to small sample sizes, exact group sizes are not reported to protect participants' confidentiality.

An attrition analysis was conducted to compare the group of participants who had available sequenced faecal sample with the rest of the FinnBrain Cohort study participants. Mothers who were included in the current study population were slightly older (mean 31.12 vs 29.97), had less depressive and anxiety symptoms at gestational week 14 (EPDS mean 4.69 vs 5.36, SCL-90 mean 3.03 vs 3.43), were highly educated (47.9% vs 29.9%), smoked less during the pregnancy (9.3% vs 18.8%) and fully breastfed more (68.9% vs 59.4) compared to those mothers who were not included in the study. Children who were included in the current study population had slightly higher percentage of C-section births (18.7% vs 15.0%) and they had slightly higher symptoms of externalizing symptoms at 2.5 years (mean 2.73 vs 2.50) compared to those children who were not included in the study. No differences were detected in the child’s symptoms, biological sex of the child, gestational age, birthweight or weight at 5-years (BMI SDS).

### Latent profiles for social-emotional and behavioural symptoms

Descriptive statistics and pairwise correlations of child symptoms are presented in Supplementary Tables S3-S4. Latent profile analysis identified three profiles for total social-emotional symptoms: low (59.0%), fluctuating (31.2%), and increasing (9.8%). Two-profile solutions (low/increasing symptoms) were identified for internalizing (93.0%/7.0%), externalizing (78.4%/21.6%), and ASD-related symptoms (91.0%/9.0%). (Supplementary Tables S5-S8, Figure 2)

**Figure 2.**
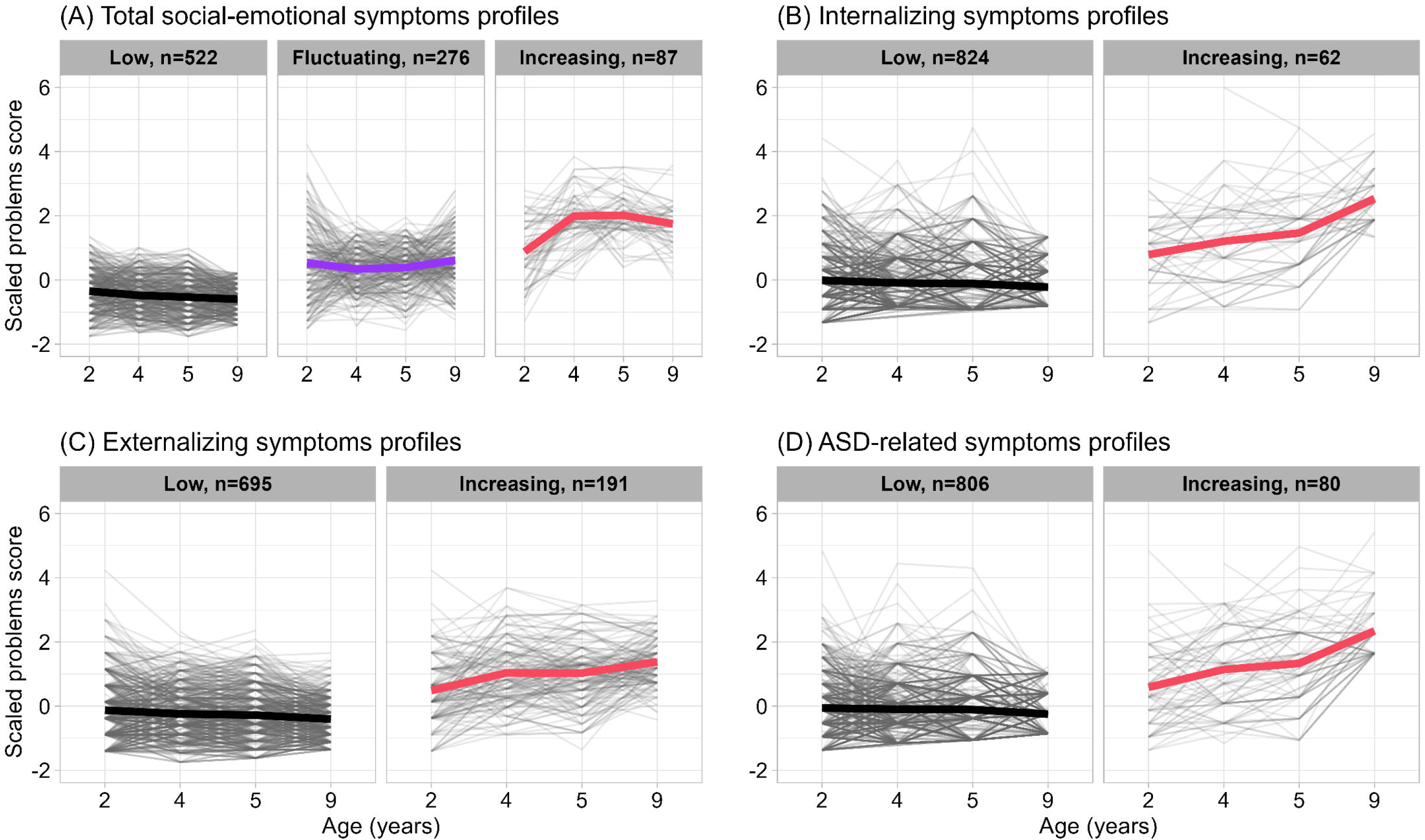
Illustration of the identified latent symptoms profiles across ages 2, 4, 5, and 9 years: (A) total social-emotional symptoms, (B) internalizing symptoms, (C) externalizing symptoms, and (D) Autism Spectrum Disorders related symptom profile (ASD-related symptoms). In each figure the mean value of symptoms per identified profile has been drawn in black, violet or red line. For total social-emotional symptoms, the increasing profile showed a clear rise of symptoms between ages 2 and 4 years, with elevated levels persisting through age 9. The fluctuating profile exhibited higher symptom levels compared to the low profile. For internalizing symptoms, the increasing profile showed a gradual rise from ages 2 to 9. For externalizing symptoms, the increasing profile showed elevated symptoms across childhood compared to low symptom profile. For ASD-related symptoms, the increasing profile showed a gradual rise from ages 2 to 9.

In all increasing symptom profiles, there were more boys than girls: total 71.3% (p<.001), internalizing 58.1% (p=0.680), externalizing 68.1%, (p<.001), and ASD-related symptoms 78.7% (p<.001).

### Alpha diversity

### Continuous alpha diversity

Slightly higher Shannon diversity was associated with higher total social-emotional problems and conduct problems scores at 5 years (Figure 3, Supplementary Table S9). Observed richness was not associated with cross-sectional social-emotional problems scores. Neither of the alpha diversity measures were associated with any of the latent social-emotional symptom profiles. No sex moderation was observed. Sensitivity analyses excluding children who had received antibiotics within 6 months prior to sample collection yielded similar results. (Supplementary Table S9)

**Figure 3.**
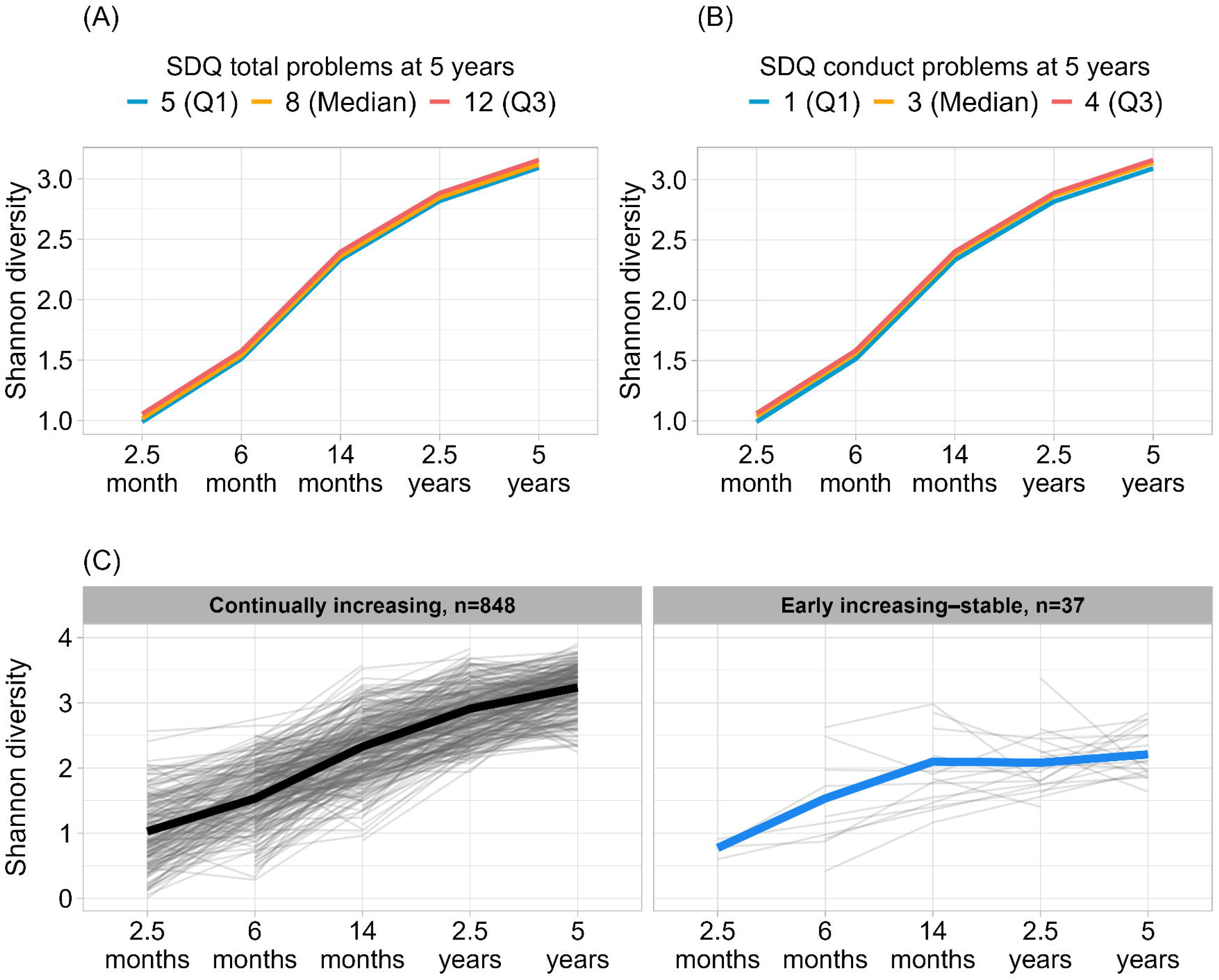
Association between SDQ (A) total problems and (B) conduct problems scores at 5 years and Shannon diversity measured at multiple timepoints. For illustrative purposes the quartiles of SDQ scores are drawn. However, SDQ scores were used as continuous variables in the mixed effects models. (C) Illustration of the identified latent Shannon diversity trajectories across ages 2.5, 6, 14 months, 2.5 and 5 years. In each panel the mean value of Shannon diversity index per identified profile has been drawn in black or blue line. The grey lines represent the individuals’ observations.

### Longitudinal latent alpha diversity trajectories

Latent trajectory analysis based on Shannon diversity identified two trajectories (entropy=0.69; Supplementary Table S10). Most children (96%) showed increasing Shannon diversity and in 4% of children diversity increased until 14 months and then plateaued (Figure 3). No optimal latent structure was identified for observed richness and was omitted from further analysis. No sex differences were observed.

No associations were found with the latent Shannon diversity trajectories and any social-emotional symptoms.

### Beta diversity

Microbial community composition was associated with child conduct problems at 5 years of age and ASD-related symptom profile, both accounting for 0.1% of the variation (PERMANOVA). Child sex had a significant interaction with the internalizing symptoms profile, accounting for 0.1% of the variation. All associations remained significant in the sensitivity analyses. (Supplementary Figure S1, Supplementary Table S11)

### Species-level differences

Conduct problems at 5 years of age were significantly associated with the abundances of 96 species, of which 66 remained significant in sensitivity analyses. *Bacteroides ovatus, Bacteroides thetaiotaomicron* and *Phocaeicola vulgatus* were more abundant in children exhibiting higher conduct problems at ages 5 and 9 years, although 9-year associations did not hold after multiple-comparison correction. *Sutterella wadsworthensis, Faecalibacterium prausnitzii and Coprococcus eutactus* were increased, while *Blautia intestinalis* and *Veillonella* species as well as several Ruminococcaceae and Lachnospiraceae species, were decreased in children with higher conduct problems at 5 years of age (Figure 4, Supplementary Table S12).

**Figure 4.**
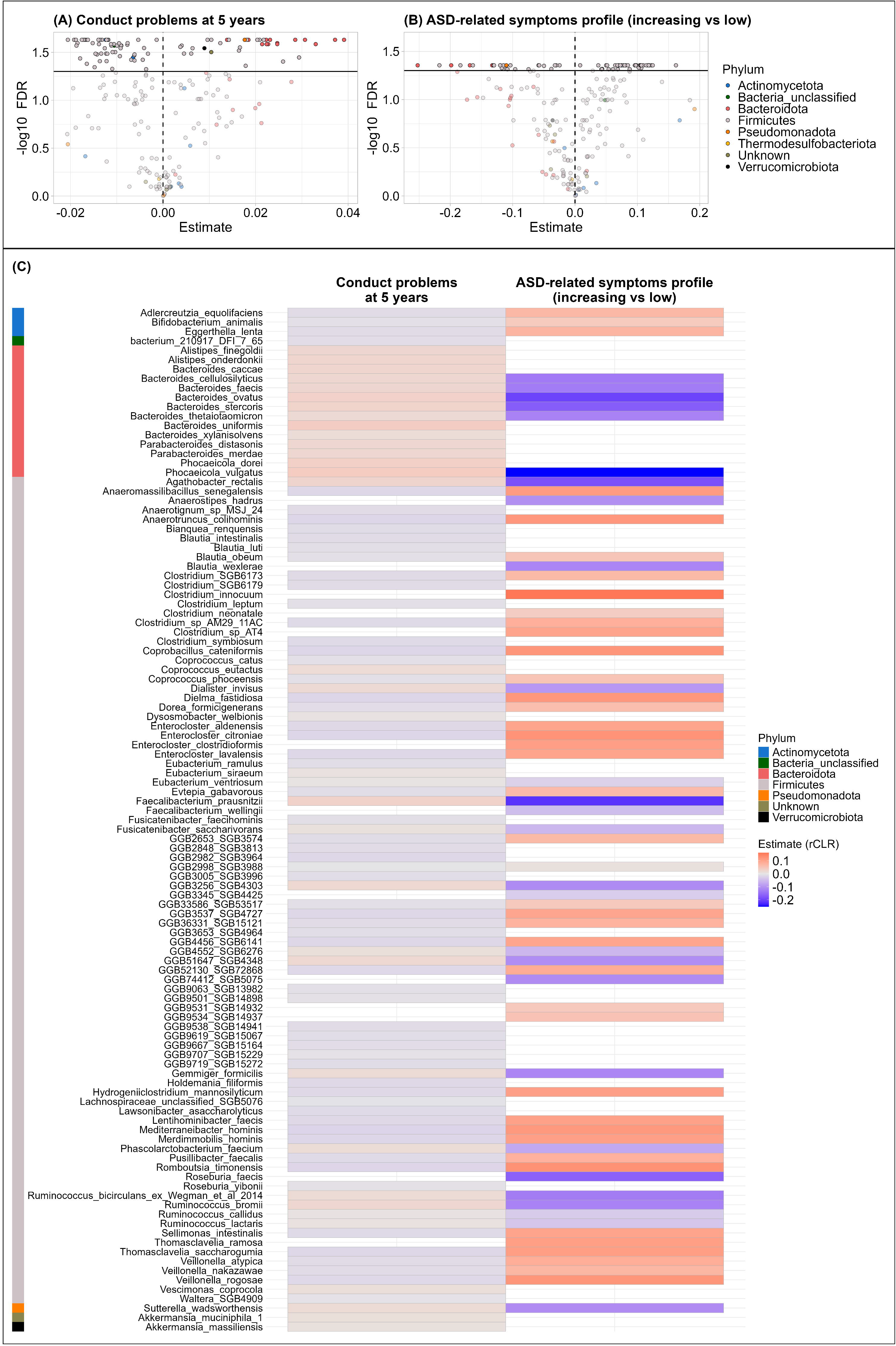
Differential abundance analyses on species level. Volcano plots showing the overall results for associations between species abundances and (A) conduct problems at 5 years of age and (B) the ASD-related symptom profile. The solid black line indicates the threshold for statistical significance (FDR-adjusted p < 0.05). Species are coloured by phylum level. (C) Heatmap showing only statistically significant associations (FDR-adjusted p < 0.05), with tile colors indicating the direction and magnitude of the effect estimates. Species are group by the phylum level.

The ASD-related symptom profile was significantly associated with the abundances of 68 species, all of which remained significant in the sensitivity analysis (Figure 4, Supplementary Table S12). For example, *Bacteroides ovatus, Bacteroides thetaiotaomicron, Phocaeicola vulgatus* and *Sutterella wadsworthensis* were less abundant in children exhibiting increasing ASD-related symptoms across childhood, while multiple *Clostridium* and *Veillonella* species were more abundant.

Multiple sex-moderation effects were observed between species abundances and the internalizing symptoms profile (Figure 5, Supplementary Table S13). In sex-stratified analyses, all species with significant sex interaction were associated with internalizing symptoms in boys, but not in girls. For example, *Escherichia coli, Bifidobacterium breve*, *Bifidobacterium longum*, and *Veillonella parvula* were more abundant in boys in the increasing internalizing-symptom profile, whereas *Streptococcus mitis, Streptococcus lactarius* and *Clostridium* species AF36_4 were less abundant.

**Figure 5.**
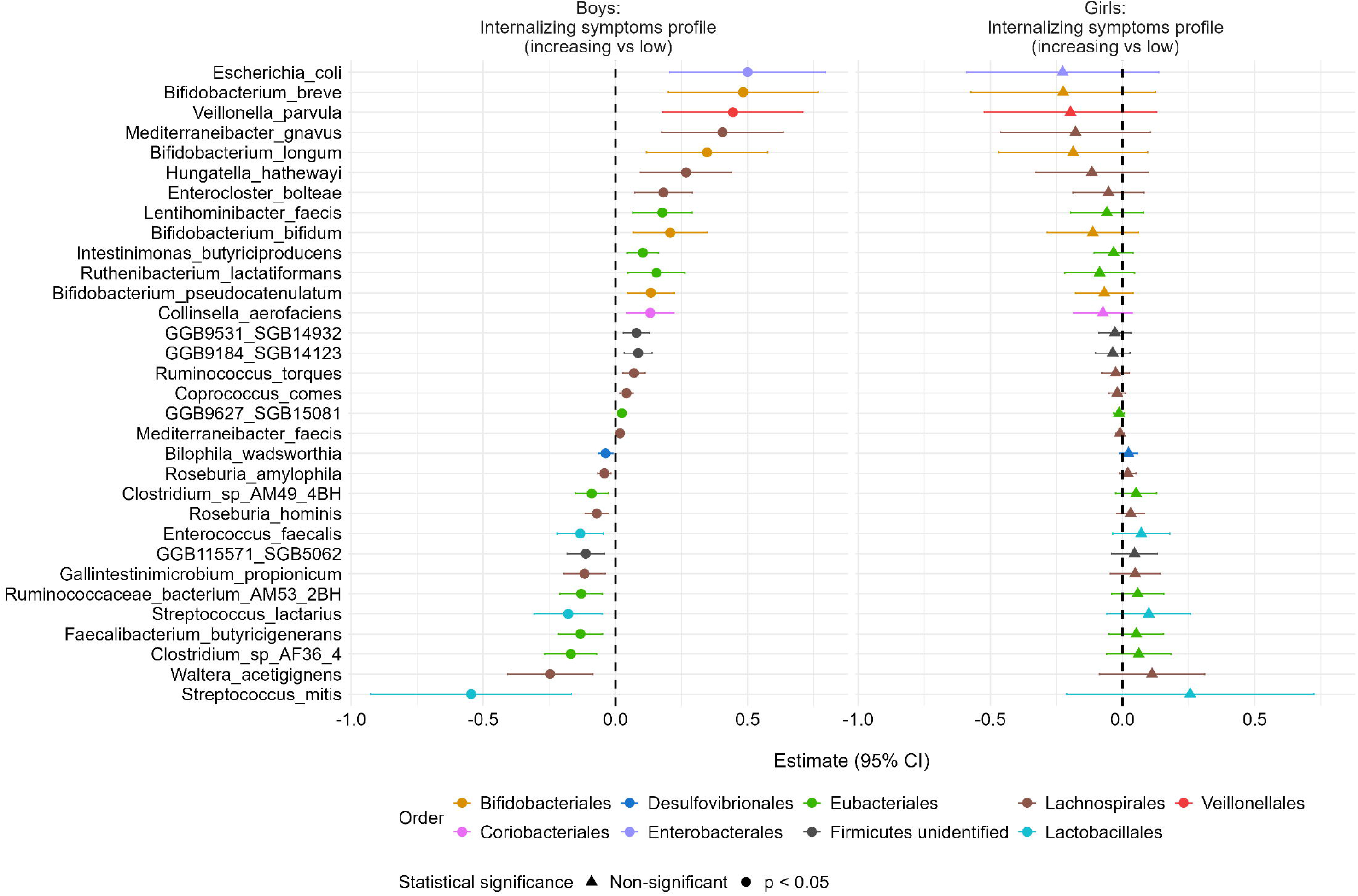
Associations between species abundances and internalizing symptom profiles, stratified by sex. Species with a significant interaction between internalizing symptoms and sex are shown, with associations presented separately for boys and girls. Different taxonomic orders are shown in different colours.

Differential prevalence analyses revealed modest associations. In the whole study population, one-point increase in conduct problems at age 5 was associated with 6% higher odds of detecting an unidentified Firmicutes species (*GGB3612 SGB4882*). Among boys, one-point increase in total problems at age 5 and in conduct problems at ages 5 and 9 were associated with 2-12% higher odds of detecting *Ruminococcus bromii.* At age 9, one-point increase in conduct problems was also associated with 7% higher odds of detecting *Anaeromassilibacillus senegalensis* and *Ruminococcus bicirculans.* After excluding children who had received antibiotics, the associations between conduct problems at age 9 and the detection of *Ruminococcus bromii* and *Anaeromassilibacillus senegalensis* among boys remained statistically significant. (Supplementary Table S14)

## Discussion

Here in this prospective longitudinal cohort study, we showed that there are several differences in the GMC in children who exhibit social-emotional and behavioural symptoms at ages 2 to 9 years. Our finding of a positive association between total social-emotional and conduct problem scores at 5 years and Shannon diversity contrasts with findings from other studies in this age group^20,28,32,34^. In a cross-sectional study with 3 to 5-year-old children, van de Wouw et al. (2024) found an association between internalizing symptoms and lower alpha diversity. In a longitudinal study by Laue et al. (2022), higher alpha diversity at 6 weeks was related to better internalizing behaviours at 3 years especially in boys. More similar to us, but in a study with smaller children, Loughman et al.^21^ found that there was a weak association between higher Shannon index and child behavioural problems at 2 years of age. We did not find any association between alpha diversity trajectories and child symptoms profiles, indicating that while the brain and the gut microbiota develop during the same time window, variance in the development of individual’s gut microbial richness and evenness alone is unlikely to influence social-emotional and behavioural symptoms in childhood.

Increased conduct problems at 5 years of age and group membership to increasing ASD symptom profiles explained variance between individuals’ GMC. GMC has been documented to be altered in children with ASD in 26 studies^23^, which supports our results. In accordance with us, most previous studies have found no association between beta diversity and internalizing symptoms, anxiety or depression^28^. However, the very low explained variance on both occasions indicates that the potential clinical relevance of this observation remains low.

Comparing results to existing studies is challenging due to variations in study designs and sequencing methods. While most previous studies utilized 16S sequencing^23,28,60^, shotgun metagenomics sequencing enables more precise species-level analyses. Additionally, confounders vary extensively, and subject ages at symptom assessment range from 2 to 18 years. Most existing research has also employed cross-sectional design and these differences likely contribute to result discrepancies. Our species-level results aligned with the meta-analysis by Campisi et al.^28^, showing decreased Firmicutes species and several Ruminococcaceae and Lachnospiraceae species in children with higher conduct problems at 5 years of age. As many of these species are anti-inflammatory SCFA producers, their reduction has been linked to depression, anxiety, and other psychiatric conditions in adults^12^. However, the role of Firmicutes is complex; increased levels of certain species within this phylum have also been associated with increased symptoms at 7 years and in adolescence^28,33^. Notably, while previous studies linked increased Lachnospiraceae to internalizing symptoms in 2- and 7-year-old children^21,33^ we observed their association with higher conduct problems at 5 years of age. While Pseudomonadota (formerly Proteobacteria) have been linked to depression, anxiety, and ASD in prior works at multiple age points^23,28^, we found limited associations within this phylum. Specifically, associations were only found between *Sutterella wadsworthensis* and conduct problems at 5 years, and the ASD-related symptoms profile, which may reflect the general population origins of our study cohort.

*Bacteroides ovatus, Bacteroides thetaiotaomicron,* and *Phocaeicola vulgatus* were consistently increased in children with higher conduct problems at both ages 5 and 9 years, though 9-year results did not survive multiple-comparison correction. This contradicts findings by Flannery et al.^31^ in a sample of 5- to 7-year-olds, where *Bacteroides fragilis* was associated with reduced levels of behavioural problems, and *Bacteroides thetaiotaomicron* associated with decreased externalizing and internalizing behaviours. *Bacteroides* species are known to have anti-inflammatory effects, although they can cause severe opportunistic infections^61^. Interestingly, these species were decreased in children with increasing ASD-related symptom profiles. While it has been suggested that different psychiatric disorders are linked to similar features in gut microbiota in adults^12^, these contrasting patterns suggest that different symptom domains relate to gut microbiota in distinct ways, which may partly reflect differences in pathophysiology and somatic involvement.^62^ Methodological differences may also contribute, as most prior studies used cross-sectional designs with diagnosed ASD, whereas our study assessed subclinical symptoms longitudinally.

The differing results in symptom profiles and cross-sectional symptoms assessments are consistent with the known clinical characteristics of these outcomes. Conduct problems are more prevalent and parents are more likely to report externalising symptoms compared to other symptom domains at the age of 5 years, potentially contributing to the prominence of GMC associations at this age^48,64,65^. Moreover, conduct problems are often episodic and reflect responses to environmental changes, compared to ASD-related symptoms that are typically persistent throughout childhood^4^, which could account for GMC showing associations with conduct problems in a cross-sectional context, and with ASD-related symptoms throughout childhood. However, since dietary restrictions are common in ASD and that alone can result in alterations in gut microbiota^66^, our results regarding association between GMC and ASD-related symptoms profile could be partially explained by reverse causation. These findings suggest that the relationship between GMC and child social-emotional and behavioural symptoms may be different depending on the stability of the given phenotype, i.e. symptom profile, and including both longitudinal and cross-sectional approaches is beneficial when studying the association between GMC and social-emotional and behavioural symptoms.

Sex differences in associations between GMC and child temperament and behaviour have been detected in early childhood^18,20^ and puberty^67^ but there are only few studies in middle childhood with sex stratified analyses. Here, we found that various species, including increased *Escherichia coli* and *Bifidobacterium* species and decreased *Streptococcus* species were associated with internalizing symptoms profile in boys, which could indicate that certain gut microbial features present differential risk by biological sex. Sex differences in stratified analyses were only found between GMC and symptom profiles and not in cross-sectionally elevated symptoms at 5 or 9 years, which could be partly explained by more neurodevelopmental nature of symptoms in boys, which tend to manifest at an earlier age^30^. Our results show that sex differences in GMC and social-emotional symptoms can be detected throughout childhood, also before puberty.

Overall, there seems to be some common signals across studies, such as altered Firmicutes species abundances, that might be driving this connection between GMC and child symptoms. However, there seem to be no conclusive results regarding single species, but rather a broader ecological change that can be detected in the gut microbiota composition. It is known that the gut microbiota is a key part of our immunological system and dysbiosis might drive inflammatory processes^68^. Via gut-brain-axis and microbiota-derived metabolites such as SCFAs, these inflammatory processes could play a role in adding to the risk of social-emotional symptoms^11^. Different response to this immunological process might explain sex differences as well, as it has been found that males are more sensitive to early life exposures such as stress and antibiotics^6,9^. Further studies with functional metagenomics and metabolomics data are needed to understand the mechanistic pathways more thoroughly.

The strengths of this study include large number of study participants, use of metagenomics data and prospective, longitudinal study design. Our dual approach with both the symptom development across childhood and cross-sectional continuous symptom scores at middle childhood gives a broader picture of the association between the gut microbiota and child symptoms. However, there are several limitations. Notably, although we have used metagenomics data, we were not able to utilize functional or metabolomics data in this work, which prevents the establishment of mechanistic links. Further, 58% of children provided only one faecal sample, most commonly at age 5. However, while intra-individual microbiome developmental patterns cannot be detected, these results reflect this phenomenon in healthy, non-selected population. While our cohort has relatively low selection bias^42^, Finnish population is comparatively homogenous in ethnicity and socioeconomic status and replication of these analyses in other populations could be beneficial. Comorbidities were not included as covariates, which may have influenced the results, as children with comorbid conditions tend to present with more severe clinical phenotypes^69^. Additionally, grouping multiple symptom domains into broader profiles (e.g., hyperactivity within externalizing symptoms) may have masked more nuanced phenotypes. However, it is also possible that some children belong in different symptom domains at different time points in childhood. Here, by including the total problems subscale we aimed to include children who exhibit higher levels of any social-emotional or behavioural symptoms throughout childhood, as this has not been done in previous studies. We did not include diet as a confounder due to insufficient data; however, diet is very complex to define as a covariate in adult populations^66^, and even more so in children, with eating patterns changing throughout childhood. We included antibiotic treatments prior to faecal sample collection as a sensitivity analyses. Relatively low numbers of antibiotics treatments were reported by parents, and there might be antibiotic courses that were left unreported. As sensitivity analyses yielded similar results to original analyses, antibiotics were unlikely to substantially alter the results. This could be due to low numbers of antibiotic use in Finland and national general practice of prescribing children narrow-spectrum antibiotics^70^, as narrow-spectrum antibiotics are less likely to cause significant dysbiosis and affect results. We did not include other medications as confounders, as they are scarce in predominantly healthy child cohort like ours, however, this could influence results.

### Conclusions

In this longitudinal study design of a population-based cohort, we found modest associations between GMC and cross-sectionally elevated conduct problems at age 5 years, as well as longitudinally increased ASD-related symptoms between ages 2 and 9 years. Sex-stratified analyses revealed significant associations with internalizing symptoms in boys aged 2 to 9 years. Our results contribute methodologically with our longitudinal approach and metagenomics sequencing data. Further research utilizing functional data is needed to discover microbial metabolic capacity and pro- and anti-inflammatory signalling pathways.

## Data Availability

Current EU and national legislation on personal data protection of sensitive data and the informed consents given by the study subjects do not permit open data sharing of data. Investigators interested in research collaboration and obtaining access to the data are encouraged to contact FinnBrain board. Contact information of the board members or FinnBrain's Principal Investigators are listed on the project website: https://sites.utu.fi/finnbrain/en/contact/.

https://zenodo.org/search?q=23879208&l=list&p=1&s=10&sort=bestmatch

## Ethics statement

The Joint Ethics Committee of South-Western Hospital District and the University of Turku gave positive statements to all sections of the study (VARHA/57/180/2011). This study has been conducted according to the Declaration of Helsinki and European General Data Protection Regulations.

## Informed consent

Written informed consent was obtained from the study participants and parents gave consents on behalf of their children.

## Code availability

The scripts are available under the Artistic License 2.0 on Zenodo (DOI: 10.5281/zenodo.23879208).

## Acknowledgements

We warmly thank all the FinnBrain families for their participation, as well as everyone involved in data collection and processing. The authors wish to acknowledge CSC – IT Center for Science, Finland, for computational resources as well as Alice S. Carter for her contribution to the development of BITSEA. This study was supported by Finnish Functional Genomics Centre, University of Turku and Åbo Akademi and Biocenter Finland.

## Supplementary Figure Legends

Supplementary Figure S1. Association between microbial community composition and child (A) conduct problems at 5 years of age, (B) ASD-related symptoms profile, and (C) internalizing symptoms profile. Beta diversity patterns are visualized using principal coordinates analysis (PCoA) based on Euclidean distances calculated from rCLR-transformed abundance data. The first two principal coordinates are plotted, with samples coloured according to psychosocial outcomes. In panel (A) quartiles of conduct problem score are illustrated. However, the formal testing was conducted using the continuous variable.

