## Supplementary figures and images for "Gut microbiota composition and social-emotional and behavioural symptoms across childhood: The FinnBrain Birth Cohort Study"

### Supplementary Figure S1

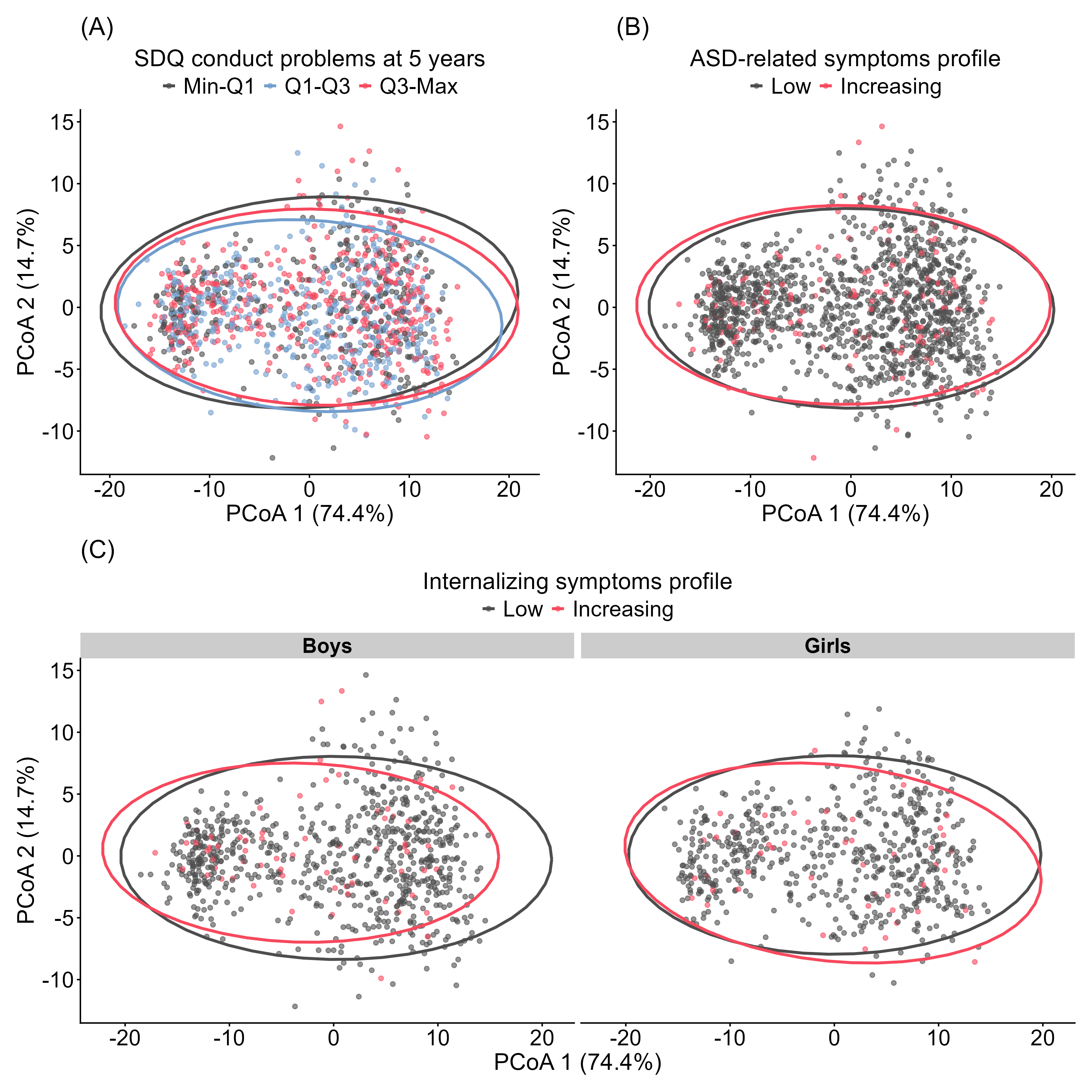
